# Cultural engagement and hospital-treated cardiovascular diseases: A 20-year prospective cohort analysis of the English Longitudinal Study of Ageing

**DOI:** 10.64898/2026.12.10.26370058

**Authors:** Pei Qin, Andrew Steptoe, Daisy Fancourt

## Abstract

**Background:** The links between cultural engagement and cardiovascular disease (CVD) remain relatively unexplored. This study leveraged linked hospital episode statistics to explore the relationship between cultural engagement and risk of incident CVD and cardiovascular mortality, as well as specific cardiovascular outcomes including coronary heart disease (CHD), stroke, heart failure, and peripheral artery disease (PAD). Using negative control outcome analyses and a comprehensive series of sensitivity analyses, we additionally evaluated the robustness of the observed associations to reverse causation, residual confounding, unmeasured confounding, and measurement error.

**Methods:** This prospective cohort study used data from the English Longitudinal Study of Ageing (ELSA), a nationally representative sample of older adults in England. Cultural engagement was measured by self-report of receptive activities (going to museums, art galleries, exhibitions, the theatre, concerts, or the opera), using wave 2 (2004/05) as baseline. Frequency of engagement with any of these activities was categorized as never, infrequent (less than once a year; once or twice a year), or frequent (every few months; monthly or more). CVD outcomes and two negative control outcomes (cancer incidence and cancer mortality) were ascertained by linkage to the national health episode data and mortality registry data up to 2024. Hazard ratios (HRs) and 95% confidence intervals (CIs) were estimated using Cox proportional hazards regression.

**Results:** Our sample comprised 6,787 individuals for analysis of cultural engagement and CVD incidence and 7,274 for cardiovascular mortality, with 2,506 developing CVD and 1,001 dying with cardiovascular disease over a mean follow-up of about 20 years. Compared to the never-engaged group, the infrequent and frequent cultural engagement groups showed decreased cumulative incidence of all CVD outcomes except for PAD. After adjusting for sociodemographic covariates, lifestyle factors, and social behaviours at baseline, frequent cultural engagement was associated with reduced risk of incident CVD (HR 0.71, 95% CI 0.62-0.82), cardiovascular mortality (0.71, 0.56-0.89), and heart failure (0.73, 0.56-0.95), but was not associated with CHD, stroke, and PAD. Associations were not found for the negative control outcomes of cancer incidence and cancer-specific mortality, despite similar social gradients for both outcomes. Sensitivity analyses were robust when further probing reverse causation, residual confounding, unmeasured confounding and competing risk.

**Conclusions:** Cultural engagement was associated with reduced risk of CVD and cardiovascular mortality, especially heart failure. These findings augment results from clinical trials on the cardiovascular benefits of regular cultural engagement and suggest the value of further exploring cultural engagement as a health-promoting behaviour for cardiovascular health.

## Introduction

Cardiovascular diseases (CVDs) are the leading cause of death and a major cause of disability worldwide ^1^. However, an estimated 79.6% of the CVD burden is attributable to modifiable risk factors, highlighting the importance of public health and preventative approaches to reducing CVD disease burden ^2^. Although established prevention approaches target behavioural and metabolic risk factors (e.g. physical inactivity, unhealthy diet, tobacco use, and harmful alcohol use), psychosocial conditions may also shape cardiovascular risk through causing chronic activation of the hypothalamic-pituitary-adrenal (HPA) axis and sympathetic nervous system, autonomic dysregulation, inflammation, impaired metabolic functioning, and negative changes in health behaviours such as physical activity, sleep, medication adherence, and healthcare utilisation. Indeed, chronic psychological stress, depression, anxiety, loneliness, social isolation, and low psychosocial wellbeing have all been associated with increased incidence of cardiovascular disease and poorer cardiovascular prognosis ^3–5^. However, much of the existing research has focused on psychosocial risk factors rather than identifying potentially protective behaviours that could be recommended as part of prevention programmes.

Engagement in arts and cultural activities is increasingly being recognised as a readily accessible health-promoting behaviour and may offer one accessible means of influencing these psychosocial determinants ^6–9^. The arts comprise both active participation in artistic activities such as dance, music, and crafts (hereafter “arts engagement”) and attendance at cultural events such as museums, galleries, exhibitions, theatres, live music events, and the cinema (hereafter “cultural engagement”) ^10^. While these activities are relatively diverse, they are all united by a common set of aesthetic ingredients (e.g. multi-sensory stimulation, creativity, imagination, aesthetic exposure, and the expression of emotions and ideas) and can also act as a vehicle to additional non-aesthetic ingredients (e.g. cognitive stimulation, social interaction, physical activity), uniquely combining these salutogenic components in a single behaviour that is embedded in everyday life and maintained over long period ^11,12^. Arts and cultural engagement may support cardiovascular health through psychological, biological, and socio-behavioural pathways that are directly implicated in CVD aetiology ^11–13^. Psychologically, cultural engagement has been associated with reductions in stress, anxiety, and depressive symptoms, alongside improved emotional regulation, positive affect, and resilience ^12^. Biologically, these effects may translate into lower psychophysiological stress reactivity, with downstream effects on autonomic, neuroendocrine, metabolic, and vascular pathways that contribute to atherosclerosis and cardiovascular dysfunction ^14–16^. Emerging molecular evidence further suggests that arts and cultural engagement is associated with proteins enriched for immune-regulatory and inflammatory-signalling pathways.^17^ Socio-behaviourally, cultural engagement can strengthen social connectedness, reduce loneliness, foster collective belonging, and encourage healthier lifestyles, all of which have been linked to lower cardiovascular risk ^18^.

However, epidemiological research linking arts and cultural engagement with cardiovascular health remains comparatively limited. A number of studies have reported long-term associations with reduced risk of experiencing some of the psychosocial risk factors for CVD. For example, arts and cultural engagement is associated with better mental wellbeing and lower risk of depressive symptoms, mental disorders and loneliness ^19–22^. Nevertheless, relatively few large population-based studies have investigated prospective associations between cultural engagement and cardiovascular disease itself. Some studies have explored the association with cardiovascular mortality but reported inconsistent findings ^23–25^. For example a public health postal survey in Sweden of 25,420 participants with an 8.3-year follow-up found a significant association between cultural engagement and cardiovascular mortality, independent of sociodemographic factors, lifestyle factors, and chronic disease at baseline ^25^. But a study of 7,922 Finnish industrial employees ^23^ and the Nord-Trøndelag Health Study (HUNT3) in Norway, including a larger sample size of 35,902 participants with 8.15 years’ follow-up ^24^, did not find an association after adjusting for sociodemographic and lifestyle factors. To our knowledge, only one study in the Swedish general population (*n* = 3,296) explored the longitudinal association between attending cultural events and the incidence of coronary heart disease (CHD), reporting higher levels of cultural participation associated with a substantially lower risk of CHD ^26^. Consequently, little is known about whether associations extend beyond CHD to other major cardiovascular conditions, including stroke, heart failure, and peripheral artery disease (PAD), which are increasingly important contributors to morbidity in ageing populations ^27^. Furthermore, residual confounding remains a persistent concern because cultural engagement is strongly socially patterned. Although previous studies have employed extensive covariate adjustment and fixed-effects approaches to address measured and unmeasured confounding ^25,26,28^, additional triangulation methods, including negative control outcomes, have not been applied in this field ^29^.

To fill in these knowledge gaps, the present study aimed to investigate the association between cultural engagement and CVD and cardiovascular mortality over a follow-up period of up to 20 years, by leveraging nationally representative data in the English Longitudinal Study of Ageing (ELSA) linked to UK national Hospital Episode Statistics (HES) in the National Health Service (NHS) Central Registry. HES data provide a detailed and objective account of diagnosed conditions requiring hospital treatment. We focused on CVD and cardiovascular mortality, using both an index of cardiovascular diagnoses as well as breakdowns of the findings by specific cardiovascular outcome (including CHD, stroke, heart failure, and PAD). First, we examined longitudinal associations between cultural engagement and (i) risk of incident CVD, (ii) cardiovascular mortality, and (iii) different specific cardiovascular outcomes contained with indices of incident CVD, adjusting for nested confounders. Second, we identified two negative control outcomes that show similar confounder profiles but lack plausible biological pathways to incident disease to test the influence of potential latent confounding. Third, we tested the persistence of findings when exploring further methodological issues such as reverse causality, measurement error, residual confounding, and unmeasured confounding.

## Methods

### Study Design and Sample

The present analysis was based on ELSA, a nationally representative panel study of participants aged 50 years or over living in private households in England. ELSA was commenced in 2002, with follow-up every two years. In this study, we analysed data at Wave 2 (2004/2005) as our baseline. ELSA received ethical approval from the National Research Ethics Service (07/H0716/48). The details of ELSA have been described in previous reports ^30^. This study followed the Strengthening the Reporting of Observational Studies in Epidemiology (STROBE) reporting guideline for cohort studies.

Participants were eligible for inclusion in the sample if they had given consent to the data linkage and were aged 50 years and over at baseline and had complete data on cultural engagement at baseline (Figure 1). This resulted in a total of 6,787 individuals included for prospective analysis of CVD and 7,427 individuals included for cardiovascular mortality, although the sample size was then allowed to vary for each ICD-10 code to maximise usage of the available data by only excluding those who had corresponding cardiovascular outcomes at or before baseline.

**Figure 1.**
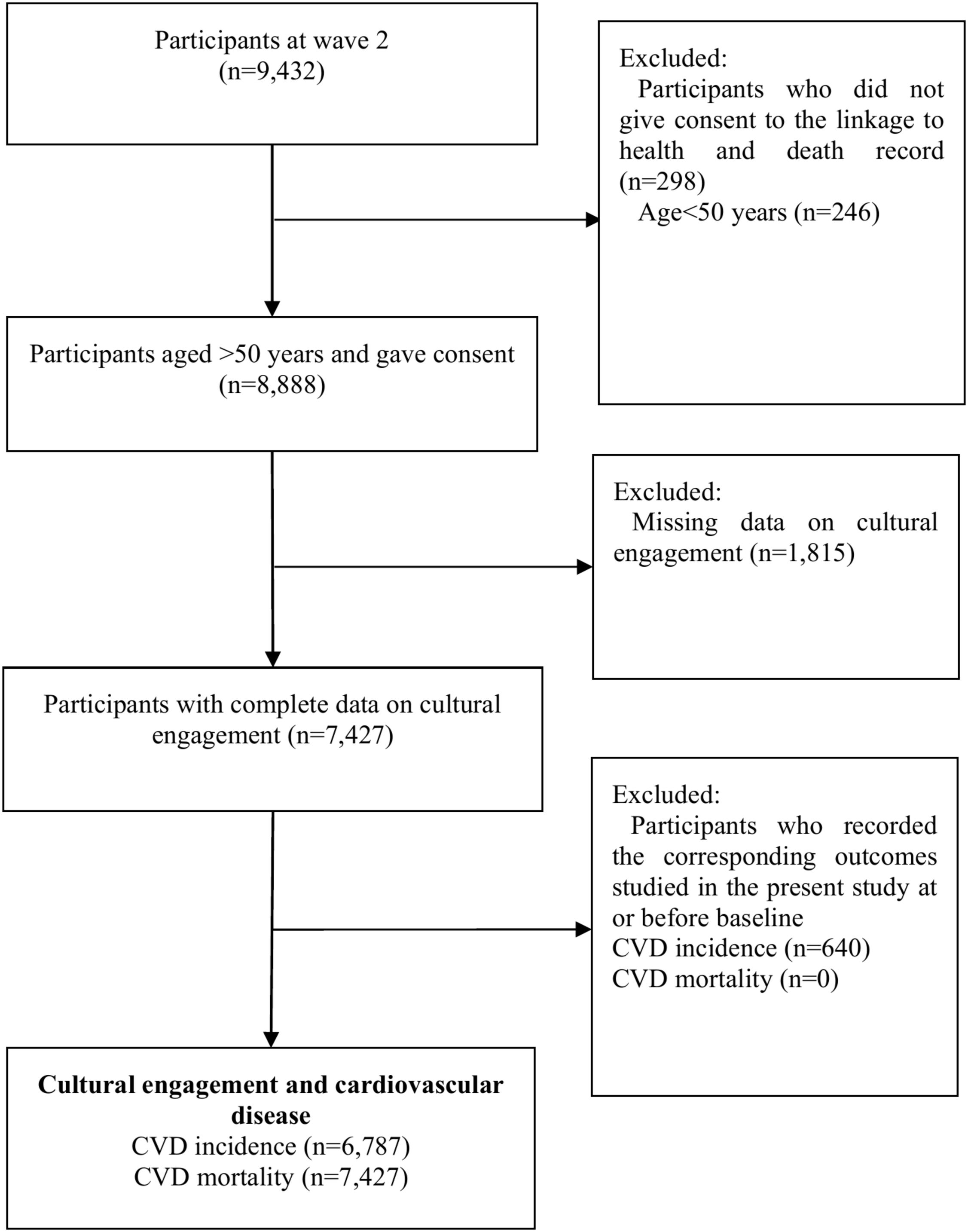
Participants’ selection.

### Measurement of cultural engagement

In the present study, cultural engagement was defined as receptive arts activities (i.e., watching or consuming arts rather than participatory engaging). Participants were asked about the frequency of visits to: (a) the cinema, (b) art galleries, exhibitions or museums, (c) theatre, concerts, or opera. For each cultural activity, participants reported how often they took part on a six-point scale: never (0), less than once a year (1), once or twice a year (2), every few months (3), once a month (4), and twice a month or more (5). We then grouped participants into three categories based on how often they engaged in any cultural activity: never, infrequent (less than once a year or once/twice a year), and frequent (every few months or more often). Sensitivity analyses tested the robustness of findings to an alternative index that computed total cultural score (thereby valuing both frequency and diversity of engagement).

### Measurement of outcomes

For participants who consented to health record linkage (97%), ELSA data were linked to de-identified Hospital Episode Statistics (HES) and national mortality records. Participants who did not consent to data linkage were excluded. We ascertained CVD during follow-up based on Hospital Episode Statistics data Admitted Patient Care (HES APC) data, and HES Outpatient (HES OP) data up to March 2024 and causes of death through linkage to the National Health Service’s Central Registry for vital status data up to November 2024, using the International Classification of Diseases Tenth Revision (ICD-10). The primary outcomes were overall CVD incidence and cardiovascular mortality. Following previous research, incident CVD was defined as the first recorded diagnosis of CHD (I20-I25), stroke (I60–I64), heart failure (I50), PAD (I70-I74), and cardiovascular death during follow-up ^31^, while cardiovascular mortality was defined as death with a cardiovascular disease diagnosis (ICD-10 codes I00-I99) listed as the underlying cause of death. As secondary outcomes, we further explored recorded diagnoses of the specific cardiovascular outcomes included within the overall definition of incident CVD, including CHD (I20-I25), stroke (I60–I64), heart failure (I50), and PAD (I70-I74).

In addition to conditioning on identified measured confounders (see below), to improve causal inference we adopted a negative control design to help account for further unmeasured confounders ^32^. Cancer incidence and cancer mortality, identified using ICD-10 codes C00-C97, were selected as negative control outcomes, as these diseases have been demonstrated to have similar demographic and socio-economic patterning to CVD in prior publications but are less plausibly affected by arts and cultural engagement ^33^. As such, associations between cultural engagement and these negative control outcomes could indicate residual confounding arising from shared social or environmental factors rather than a specific effect of cultural engagement on CVD.

For each health outcome, participants with that specific health condition at or before baseline ascertained from the linked health registry data were excluded from the analysis of incident hospital-treated conditions. Supplementary Table 1 shows the different ICD-10 code lists, sample size and incident cases in the main analysis.

### Covariates

We identified covariates considered likely to confound the associations between cultural engagement and CVD outcomes using a directed acyclic graph (DAG) framework (Supplementary Figure 1). Sociodemographic characteristics included age (years), sex (male or female), educational attainment (no qualifications, basic qualifications, high school qualifications, or college degree or higher), ethnicity (White or non-White), total net non-housing wealth (quintiles), marital status (married/cohabiting or not), employment status (full-time, part-time, or not employed), and occupational class (managerial/professional, intermediate, small employer/self-employed, lower supervisory/technical, or semi-routine occupations, based on the National Statistics Socio-economic Classification). When baseline data were missing, values from the nearest subsequent wave were used.

We also identified a number of further behavioural factors that could influence both cultural engagement and morbidity/mortality (particularly if indicative of prodromal effects of imminent morbidity on cultural behaviours) but were less reliable as confounders as they could also lie on the causal pathway (i.e. as consequences of cultural engagement) ^34^. These were adjusted for in subsequent models to allow comparison with and without their inclusion. Lifestyle covariates included smoking status (never, ever or current smokers), alcohol consumption frequency (≥5 days/week vs. <5 days/week), and sedentary behaviour (sedentary vs. active). Individuals were categorised as sedentary if engaging in mild, moderate or vigorous activity less than once a week. Social covariates included living alone (yes or no), social isolation (yes or no), and participation in other community activities (yes/no). Social isolation was defined as having less than monthly contact, by telephone, email, or face-to-face, with any social ties (friends, children, or other relatives). Community activities included membership of, or participation in, organisations such as political, environmental, neighbourhood, religious, charitable, educational, social, or sports groups, as well as any other societies.

Finally, we considered whether reported associations between cultural engagement and health outcomes could be byproducts of prodromal effects, with early symptoms leading to a progressive reduction in leisure activities ^35^. While we excluded people with incident CVD at baseline, we also ran sensitivity analyses additionally adjusting for health-related confounders included body mass index [BMI], number of chronic diseases derived from 16 self-reported health conditions (i.e., hypertension, diabetes, cancer, angina, myocardial infarction, heart failure, heart murmur, arrhythmia, stroke, osteoporosis, lung disease, psychiatric conditions, arthritis, asthma, Parkinson’s disease, and dementia), and functional disability at baseline. Functional disability was assessed using the Activities of Daily Living (ADL) scale. Participants reported whether they had difficulty in six basic activities (dressing, walking across a room, bathing or showering, eating, getting in or out of bed, and using the toilet) because of a physical, mental, emotional, or memory problem. Difficulties expected to last less than three months were excluded. The number of reported difficulties was summed to generate an ADL score ranging from 0 to 6, with higher scores indicating greater functional disability. Mobility was assessed using 10 self-reported activities. A score of 0–10 was calculated by summing activities with reported difficulty, with higher scores indicating greater mobility limitations. Participants with a score ≥1 were classified as having mobility difficulties.

### Statistical analyses

In the main analysis, we performed complete case analysis, describing the baseline characteristics and comparing group differences only in the prospective CVD mortality sample, as it had a larger sample size and encompassed all the participants included in the analysed sample of CVD incidence and specific cardiovascular outcomes. Group differences were compared by using analysis of variance (ANOVA) for continuous variables and chi-squared tests for categorical variables.

The Kaplan-Meier method was used to estimate the cumulative incidence of CVD outcomes, and differences in curves were tested by the log-rank test. Separate Cox proportional hazards regression models were used to estimate the hazard ratios (HRs) and 95% confidence intervals (CIs). Proportional hazard assumptions were tested using Schoenfeld residuals tests. Variance inflation factors (VIFs) were calculated to test the presence of multicollinearity among the variables. Model 1 adjusted for demographics and economic factors; model 2 additionally adjusted for health behaviours; model 3 additionally adjusted for social behaviours.

A series of sensitivity analyses were performed to assess potential biases and the robustness of the findings ^29^. 1) To test whether results were heavily influenced by reverse causality, such as people with imminent diagnoses already experiencing prodromal symptoms that could influence their cultural engagement, we undertook further analyses excluding participants who had incident disease within 2 years. 2) To test the robustness of the findings to reverse association, we performed sensitivity analyses with additional adjustment for BMI and the number of self-reported chronic conditions at baseline, as these factors may indicate underlying prodromal disease that could affect cultural engagement before the onset of morbidity. However, they could also lie on the causal pathway; if so, this analysis could help to assess the robustness of the findings to potential overadjustment. 3) To evaluate the robustness of the findings to baseline functional status, which may act as either a confounder or a mediator, sensitivity analyses were conducted by additionally adjusting for ADL sum score at baseline. 4) To evaluate the robustness of the findings to baseline mobility limitations, which may act as either a confounder or a mediator, we conducted sensitivity analyses by additionally adjusting for baseline mobility difficulties, because limitations in mobility and physical functioning may restrict participation in social and cultural activities while also being associated with subsequent cardiovascular risk. 5) Adjusting for time-varying variables (lifestyle factors and social covariates) at wave 1 (pre-baseline) instead of those at wave 2 (baseline) was performed to test the robustness of the findings to confounding by pre-baseline factors. 5) To assess the sensitivity of our findings to unmeasured confounding, we calculated E-values, which indicate the minimum magnitude of association that an unmeasured confounder would require with both the exposure and the outcome to fully account for the observed associations, beyond the measured covariates ^36^. 6) To consider robustness to alternative statistical choices, competing-risk regression was performed using the Fine–Gray sub-distribution hazards model, treating death before the occurrence of the outcome as the competing event. 7) To evaluate the potential bias of the cultural engagement index in capturing patterns of cultural behaviour, we constructed an alternative index that jointly accounted for both the frequency and diversity of cultural engagement by summing the reported frequency in the three types of cultural activities and generating a score of 0-15. 8) We also performed a final set of sensitivity analyses using a different definition of CVD (I21–I22; I60–I64; CVD death I00–I99), which is a commonly used definition of main adverse cardiovascular event ^37^, and also using heart failure (I50, I11.0, I13.0, I13.2). We also added an analysis of cerebrovascular disease (I60-I69) to examine whether the associations were consistent or different when a wider spectrum of cerebrovascular conditions was considered ^38^. Finally, we examined lung and colorectal cancers as negative-control outcomes to explore potential residual confounding by shared lifestyle-related and socioeconomic risk factors. These outcomes were selected because their established risk factors overlap, to varying degrees, with those of cardiovascular disease ^39,40^. We also considered that cancer-specific associations may provide complementary information to analyses using overall cancer as an outcome.

All analyses were conducted using R, version 4.3.2 (R Foundation for Statistical Computing). Two-sided p-values were calculated and were considered statistically significant if the p-value was less than 0.05. All analyses of linked health records were conducted within the UCL Data Safe Haven; an ISO 27001-certified secure research environment, under a Secure Access Licence.

## Results

Overall, 55.2% were women, 97.8% were of White ethnicity, and the sample had a mean age of 65.4 years (SD 9.6) at baseline (Table 1). In the analysis sample for CVD incidence, during a median follow-up of 16.9 years, 2,506 participants (36.9%) developed CVD. In the analysis sample for cardiovascular mortality with a median follow-up of 19.8 years,1,001 participants (13.5%) died from CVD-related causes. Among 7,427 participants, 1,642 (22.1%) reported never engaging in any cultural activities, 3,096 (41.7%) engaged infrequently (less than once a year up to twice a year), and 2,689 (36.2%) engaged frequently (every few months or more).

**Table 1.** Baseline characteristics.

|  | **Overall** | **Cultural engagement** |  |  |  |
|  |  | **Never** | **Infrequent** | **Frequent** | **P** |
|---|---|---|---|---|---|
| n | 7427 | 1642 | 3096 | 2689 |  |
| Age (mean (SD)) | 65.57 (9.77) | 69.79 (10.77) | 65.07 (9.44) | 63.57 (8.67) | **<0.001** |
| Women (%) | 4086 (55.0) | 866 (52.7) | 1665 (53.8) | 1555 (57.8) | **0.001** |
| Education group (%) |  |  |  |  | **<0.001** |
| No educational qualifications | 2539 (34.2) | 1015 (61.8) | 1047 (33.8) | 477 (17.7) |  |
| Basic qualifications | 2395 (32.2) | 408 (24.8) | 1151 (37.2) | 836 (31.1) |  |
| High school qualifications | 536 (7.2) | 62 (3.8) | 227 (7.3) | 247 (9.2) |  |
| College degree or higher | 1957 (26.3) | 157 (9.6) | 671 (21.7) | 1129 (42.0) |  |
| Ethnicity: White (%) | 7313 (98.5) | 1612 (98.2) | 3054 (98.7) | 2647 (98.4) | 0.396 |
| Marital status: married or cohabiting (%) | 0.70 (0.46) | 0.60 (0.49) | 0.73 (0.44) | 0.73 (0.45) | **<0.001** |
| Wealth quintile (%) |  |  |  |  | **<0.001** |
| Lowest fifth | 1345 (20.0) | 547 (38.4) | 521 (18.6) | 277 (11.1) |  |
| 2nd fifth | 1345 (20.0) | 353 (24.8) | 584 (20.8) | 408 (16.3) |  |
| 3rd fifth | 1345 (20.0) | 243 (17.0) | 602 (21.5) | 500 (20.0) |  |
| 4th fifth | 1345 (20.0) | 159 (11.2) | 605 (21.6) | 581 (23.3) |  |
| Highest fifth | 1345 (20.0) | 124 (8.7) | 489 (17.5) | 732 (29.3) |  |
| Employment: Working full or part time | 2353 (33.2) | 275 (17.1) | 1030 (34.7) | 1048 (41.6) | **<0.001** |
| Occupational status |  |  |  |  | **<0.001** |
| Managerial and professional | 2426 (33.1) | 258 (16.2) | 915 (29.9) | 1253 (47.0) |  |
| Intermediate | 1088 (14.9) | 154 (9.6) | 478 (15.6) | 456 (17.1) |  |
| Small employers and self-employed | 769 (10.5) | 172 (10.8) | 358 (11.7) | 239 (9.0) |  |
| Lower supervisory and technical | 772 (10.5) | 244 (15.3) | 332 (10.9) | 196 (7.3) |  |
| Semi-routine | 2266 (31.0) | 769 (48.2) | 973 (31.8) | 524 (19.6) |  |
| Smoking status (%) |  |  |  |  | **<0.001** |
| Never | 2733 (36.8) | 488 (29.7) | 1111 (35.9) | 1134 (42.2) |  |
| Ever | 3611 (48.6) | 754 (45.9) | 1541 (49.8) | 1316 (48.9) |  |
| Current | 1083 (14.6) | 400 (24.4) | 444 (14.3) | 239 (8.9) |  |
| Alcohol: >=5 times/week (%) | 1787 (24.1) | 299 (18.2) | 664 (21.4) | 824 (30.6) | **<0.001** |
| Sedentary (%) | 503 (6.8) | 272 (16.6) | 160 (5.2) | 71 (2.6) | **<0.001** |
| Social isolated (%) | 1909 (27.0) | 687 (46.8) | 777 (26.2) | 445 (16.9) | **<0.001** |
| No community activities (%) | 479 (6.4) | 171 (10.4) | 178 (5.7) | 130 (4.8) | **<0.001** |
| Live alone (%) | 1731 (23.3) | 533 (32.5) | 639 (20.6) | 559 (20.8) | **<0.001** |

### Is cultural engagement related to incident CVD and cardiovascular mortality?

When restricting our sample to individuals who had no medical record of being diagnosed with each CVD outcome, Kaplan-Meier curves demonstrated significant differences in CVD incidence and CVD mortality across cultural engagement groups (log-rank p < 0.001), with participants reporting more frequent cultural engagement experiencing a lower cumulative incidence of CVD during follow-up (Figure 2). When exploring the sub-components of the CVD index, the association was present most clearly for CHD and heart failure.

**Figure 2.**
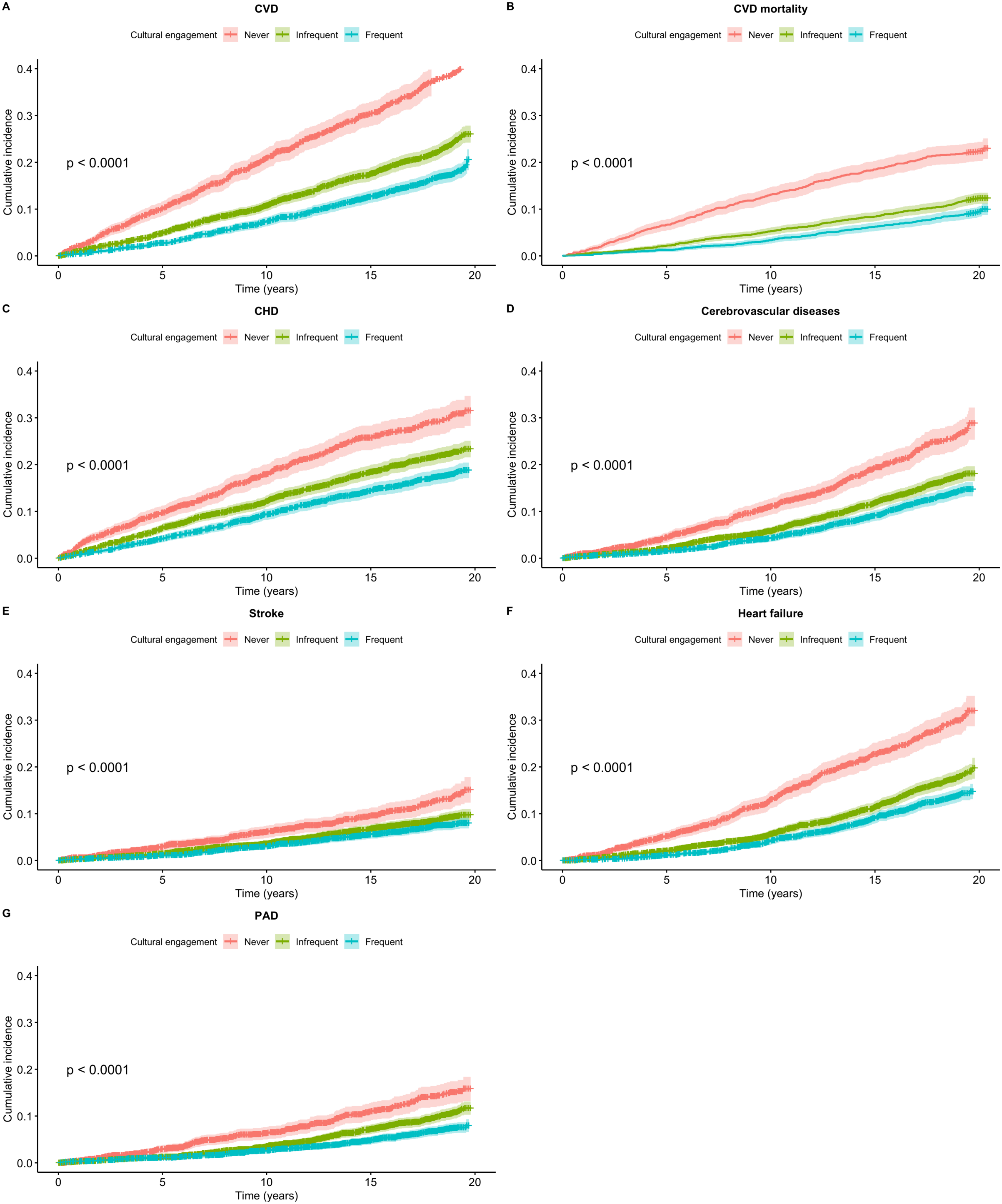
Cumulative incidence for cardiovascular diseases among people with different arts engagement groups (never engaged as reference) with 20-year follow-up. This figure shows cumulative incidence without covariate adjustment. CHD, coronary heart disease; PAD, peripheral artery disease

In Cox proportional hazards regression models adjusted just for socio-demographic covariates, cultural engagement was related to a lower hazard of developing CVD and cardiovascular mortality (Figure 3). When adjusting for socio-demographics, health-related behaviours, and social connections, the association persisted both for CVD (HR for frequent cultural engagement = 0.76, 95% CI 0.66-0.87), and cardiovascular mortality was attenuated (HR for frequent cultural engagement = 0.70, 95% CI 0.57-0.86).

**Figure 3.**
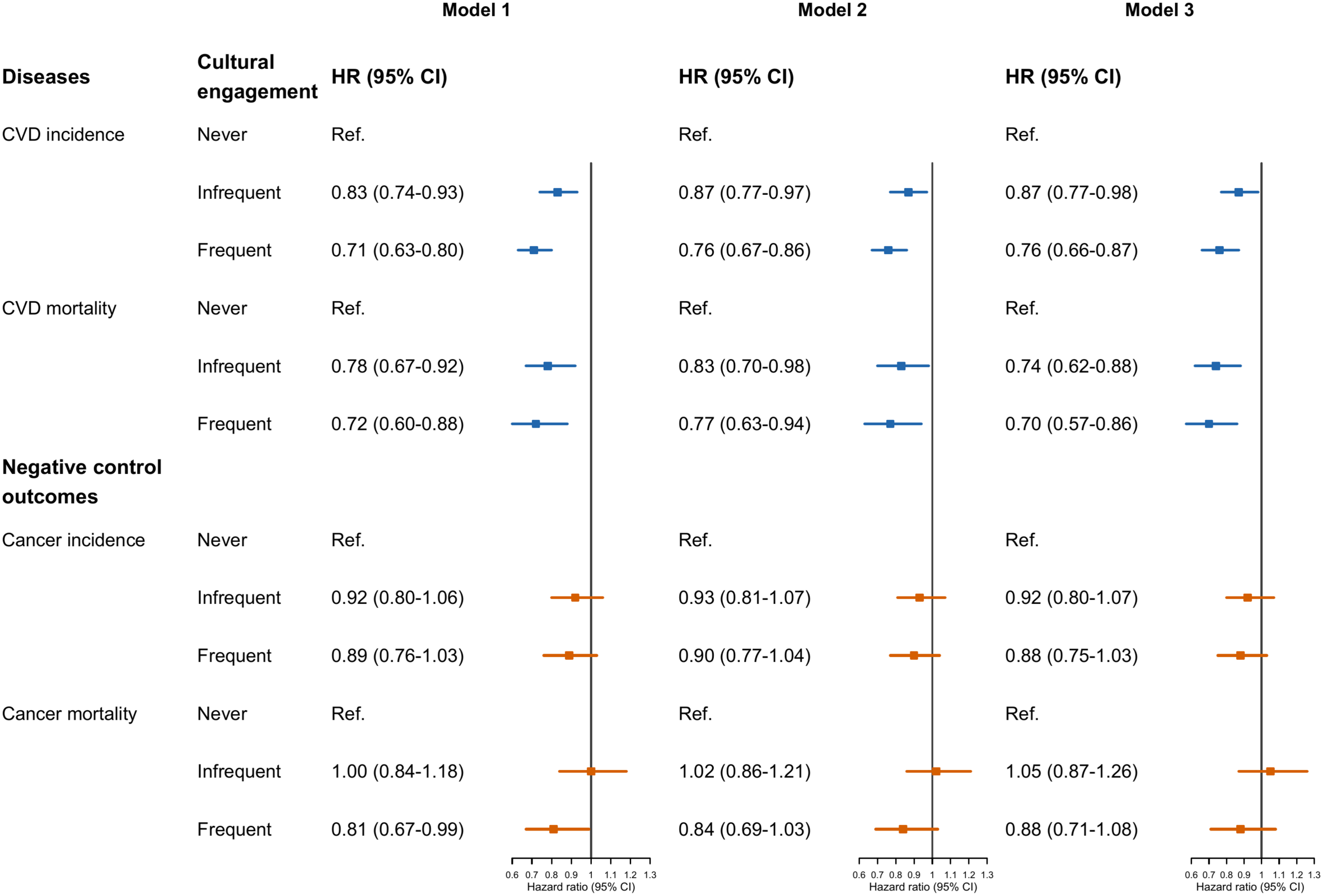
Association between cultural engagement and cardiovascular disease incidence and mortality with up to 20-year follow-up. Model 1 adjusted for socio-demographic and economic factors (age, gender, ethnicity, education, marital status, wealth, employment, and occupational status) at baseline. Model 2 further adjusted for lifestyle factors (smoking, alcohol drinking, and sedentary behavior) at baseline. Model 3 further adjusted for social covariates (living alone, social isolation, and engagement in other community activities) at baseline.

For the specific cardiovascular outcomes, cultural engagement was related to a lower hazard of CHD, heart failure, and PAD in model 1 adjusted only for socio-demographic covariates (Figure 4). After additionally adjusting for health behaviours, the association became non-significant for CHD, stroke and PAD, but cultural engagement remained associated with lower risk of heart failure (frequent cultural engagement: HR = 0.69, 95% CI 0.57-0.83). This association also persisted after considering social connections (frequent cultural engagement: HR = 0.68, 95% CI 0.55-0.83).

**Figure 4.**
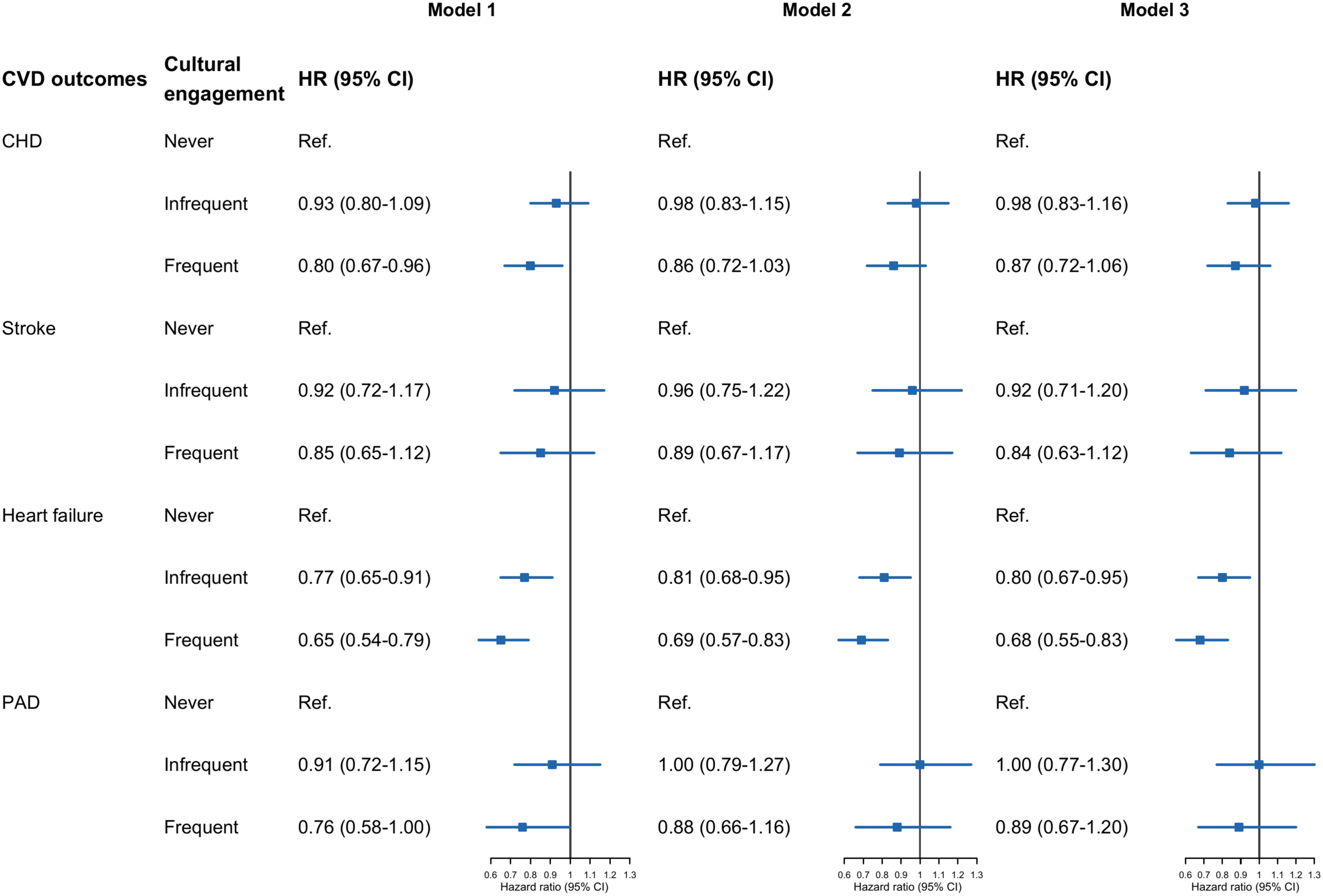
Association between cultural engagement and specific cardiovascular outcomes with up to 20-year follow-up. CHD, coronary heart disease; PAD, peripheral artery disease Model 1 adjusted for socio-demographic and economic factors (age, gender, ethnicity, education, marital status, wealth, employment, and occupational status) at baseline. Model 2 further adjusted for lifestyle factors (smoking, alcohol drinking, and sedentary behavior) at baseline. Model 3 further adjusted for social covariates (living alone, social isolation, and engagement in other community activities) at baseline.

### Could results be explained by persistent latent socio-economic confounding?

We used negative control outcomes to assess unmeasured or residual confounding and examined whether cultural engagement was associated with these outcomes ^32^. Across the follow-up period (max 20 years), the incidence of CVD was 36.9%, slightly higher than the 27.6% reported for cancer incidence; the incidence of CVD mortality was 13.5%, similar to the 14.6% for cancer mortality (Supplementary Table 1). The outcomes of CVD and the negative control outcomes had similar patterns of predictors (Supplementary Figures 2-3). For example, CVD and cancer were more common amongst women, as was cardiovascular mortality and cancer mortality; current smoking was related to higher risk of CVD and cancer, similarly across cardiovascular mortality and cancer mortality; working full-time or part-time was related to similarly lower risk of CVD and cancer as well as cardiovascular mortality and cancer mortality. There was no difference based on education, marital status, job, living alone, alcohol, social isolation or no community activities amongst the outcomes or corresponding negative controls. Thus, the negative controls were deemed appropriate comparison outcomes. No associations were observed between cultural engagement and cancer incidence and cancer mortality, either in the model that adjusted for sociodemographic factors and health behaviours or the fully adjusted model (Figure 3).

### How robust are the findings to reverse causality, unmeasured or residual confounding, competing risk, measurement error?

To evaluate the robustness of our findings, we undertook five further sets of analyses (Table 2). For reverse causality, excluding those with diagnoses shortly after baseline showed that cultural engagement remained significantly associated with CVD and cardiovascular mortality in the full adjustment model. For the potential influence of unmeasured or residual confounding, results were maintained after (i) adjusting for baseline BMI and number of chronic conditions, (ii) adjusting for baseline ADL sum score plus confounders, (iii) adjusting for mobility difficulties, and (iv) after adjustment for pre-baseline health behavioural and social factors.

**Table 2.**
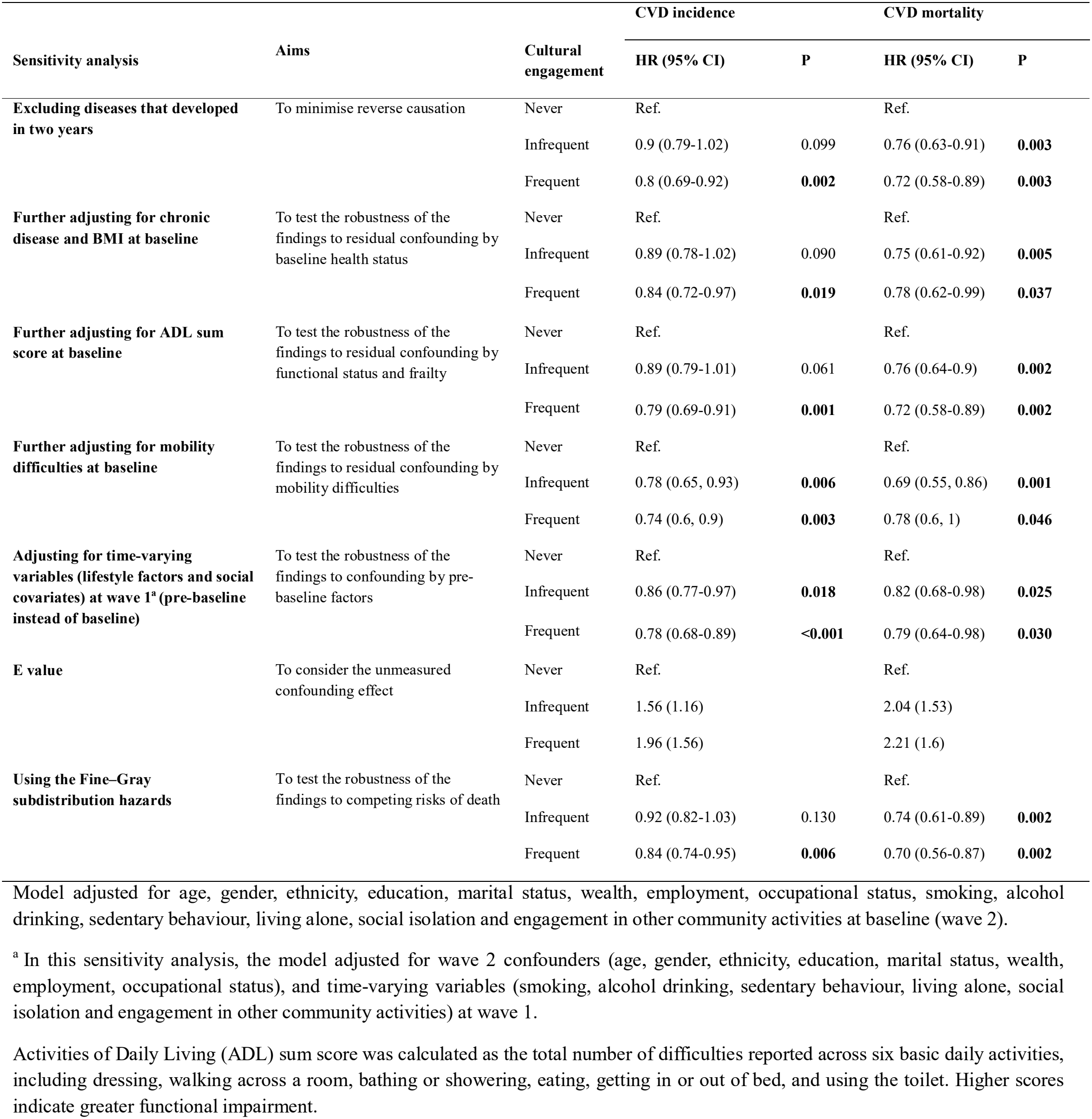
Sensitivity analyses of cultural engagement and CVD incidence and mortality.

|  |  |  | **CVD incidence** |  | **CVD mortality** |  |
| **Sensitivity analysis** | **Aims** | **Cultural engagement** | **HR (95% CI)** | **P** | **HR (95% CI)** | **P** |
|---|---|---|---|---|---|---|
| **Excluding diseases that developed in two years** | To minimise reverse causation | Never | Ref. |  | Ref. |  |
|  |  | Infrequent | 0.9 (0.79-1.02) | 0.099 | 0.76 (0.63-0.91) | **0.003** |
|  |  | Frequent | 0.8 (0.69-0.92) | **0.002** | 0.72 (0.58-0.89) | **0.003** |
| **Further adjusting for chronic disease and BMI at baseline** | To test the robustness of the findings to residual confounding by baseline health status | Never | Ref. |  | Ref. |  |
|  |  | Infrequent | 0.89 (0.78-1.02) | 0.090 | 0.75 (0.61-0.92) | **0.005** |
|  |  | Frequent | 0.84 (0.72-0.97) | **0.019** | 0.78 (0.62-0.99) | **0.037** |
| **Further adjusting for ADL sum score at baseline** | To test the robustness of the findings to residual confounding by functional status and frailty | Never | Ref. |  | Ref. |  |
|  |  | Infrequent | 0.89 (0.79-1.01) | 0.061 | 0.76 (0.64-0.9) | **0.002** |
|  |  | Frequent | 0.79 (0.69-0.91) | **0.001** | 0.72 (0.58-0.89) | **0.002** |
| **Further adjusting for mobility difficulties at baseline** | To test the robustness of the findings to residual confounding by mobility difficulties | Never | Ref. |  | Ref. |  |
|  |  | Infrequent | 0.78 (0.65, 0.93) | **0.006** | 0.69 (0.55, 0.86) | **0.001** |
|  |  | Frequent | 0.74 (0.6, 0.9) | **0.003** | 0.78 (0.6, 1) | **0.046** |
| **Adjusting for time-varying variables (lifestyle factors and social covariates) at wave 1<sup>a</sup> (pre-baseline instead of baseline)** | To test the robustness of the findings to confounding by pre-baseline factors | Never | Ref. |  | Ref. |  |
|  |  | Infrequent | 0.86 (0.77-0.97) | **0.018** | 0.82 (0.68-0.98) | **0.025** |
|  |  | Frequent | 0.78 (0.68-0.89) | **<0.001** | 0.79 (0.64-0.98) | **0.030** |
| **E value** | To consider the unmeasured confounding effect | Never | Ref. |  | Ref. |  |
|  |  | Infrequent | 1.56 (1.16) |  | 2.04 (1.53) |  |
|  |  | Frequent | 1.96 (1.56) |  | 2.21 (1.6) |  |
| **Using the Fine–Gray subdistribution hazards** | To test the robustness of the findings to competing risks of death | Never | Ref. |  | Ref. |  |
|  |  | Infrequent | 0.92 (0.82-1.03) | 0.130 | 0.74 (0.61-0.89) | **0.002** |
|  |  | Frequent | 0.84 (0.74-0.95) | **0.006** | 0.70 (0.56-0.87) | **0.002** |

Model adjusted for age, gender, ethnicity, education, marital status, wealth, employment, occupational status, smoking, alcohol drinking, sedentary behaviour, living alone, social isolation and engagement in other community activities at baseline (wave 2).
<sup>a</sup> In this sensitivity analysis, the model adjusted for wave 2 confounders (age, gender, ethnicity, education, marital status, wealth, employment, occupational status), and time-varying variables (smoking, alcohol drinking, sedentary behaviour, living alone, social isolation and engagement in other community activities) at wave 1.
Activities of Daily Living (ADL) sum score was calculated as the total number of difficulties reported across six basic daily activities, including dressing, walking across a room, bathing or showering, eating, getting in or out of bed, and using the toilet. Higher scores indicate greater functional impairment.

Although our negative control design provides one way of considering residual confounding, it remains possible that further unmeasured or unidentified variables that influence both CVD and our negative controls could be acting as confounders. The E-values for the point estimates for frequent cultural engagement were 1.56 and 1.96 for CVD incidence and mortality, respectively (Table 2). For comparison, in the CVD incidence, the strongest measured confounder (smoking status) was associated with the outcome with a risk ratio of 1.59 (95% CI 1.38-1.84) for current smoking, followed by sedentary behaviours (RR=1.46, 95% CI 1.22-1.74). In sensitivity analyses using lung and colorectal cancer as negative control outcomes, neither outcome showed a statistically significant association with cultural engagement (Supplementary Table 2). Therefore, only an unmeasured confounder with a magnitude of association exceeding that of these strongest confounders currently adjusted for in the model could fully account for the observed association.

When using alternative ICD-10 definitions of cardiovascular outcomes that have been used in previous studies, reflecting variation in outcome ascertainment across the literature, the findings for CVD incidence and heart failure remained (Supplementary Table 2). When further exploring cerebrovascular disease, frequent cultural engagement was found to be associated with a lower risk in the fully adjusted model (HR, 0.71 95% CI 0.58-0.87). When considering an alternative index of cultural engagement capturing frequency and diversity, the results were broadly aligned for CVD incidence and mortality, and higher tertiles of engagement were associated with lower risk of CHD (0.82, 95% CI 0.69-0.98), stroke (0.71, 95% CI 0.53-0.93), and heart failure (0.72, 95% CI 0.59-0.87) in the fully adjusted model (Supplementary Table 3).

## Discussion

In this nationally representative cohort of older adults, cultural engagement was associated with a lower hazard of subsequent CVD incidence and cardiovascular mortality over long-term follow-up. These findings provide important advances on previous literature reporting preventative effects of cultural engagement. First, they highlight that cultural engagement is not only related to cardiovascular mortality, but also to CVD incidence, and some specific cardiovascular outcomes such as heart failure. Second, the combination of long follow-up, nested confounder adjustment, negative control outcomes, and a series of sensitivity analyses provide a stronger causal triangulation framework than has typically been applied. It is notable that the magnitude of protective associations identified is comparable to other established behavioural determinants of CVD reported previously, such as physical activity, where prospective meta-analyses have reported 20-30% lower risk of CVD incidence and CVD mortality amongst more active individuals ^41^. However, this indirect comparison should be interpreted cautiously given heterogeneity in study designs.

Previous studies focused on cultural engagement and cardiovascular mortality have reported inconsistent findings ^23–25^. However, challenges in the previous literature include relatively short follow-ups (<10 years) that may lack sufficient time for CVD events to occur, age groups involving younger adults where CVD events are less common, and (in some instances) subjective rather than objective reporting of diagnoses. By focusing on adults over the age 50, linked hospital records and a longer follow-up of up to 20 years, our study provides more robust data for exploring this question. One prior study had reported an association between cultural engagement and CHD incidence ^26^. However, we only found this association for CHD in minimally adjusted models (as for PAD), with much clearer associations found for heart failure and overall CVD incidence. The differential findings across these specific cardiovascular outcomes may reflect differences in their underlying pathophysiology. CHD and PAD are primarily manifestations of atherosclerotic disease, whereas heart failure is a complex and multifactorial condition influenced not only by atherosclerosis but also by other processes such as haemodynamic stress, neurohormonal and autonomic dysregulation, systemic inflammation, and metabolic dysfunction ^42^. Cultural engagement may potentially influence some of these pathways through reduced psychosocial stress, inflammation, endothelial function, greater social interaction, and healthier behavioural profiles ^12^, potentially making it more relevant to the development of heart failure than other cardiovascular outcomes. However, evidence that these mechanisms specifically explain a stronger association with heart failure than with CHD or PAD remains limited and needs further exploration. Moreover, the association was observed for the broader cerebrovascular disease outcome but results for stroke alone were more variable depending on the way we measured the exposure. Cerebrovascular disease encompasses a wider spectrum of vascular conditions, some of which involve chronic cerebral microvascular and endothelial dysfunction, inflammation, oxidative stress, and impaired cerebral blood-flow regulation ^43^. Similar to the potential mechanism on the findings of the heart failure rather than CHD and PAD, stress regulation, inflammation, physical activity, and possibly vascular/endothelial function, that may be affected by cultural engagement are important contributors of chronic cerebrovascular processes (such as small vessel disease or insidious white matter changes) rather than sudden, acute ischemic or hemorrhagic stroke events ^43,44^. Further studies examining specific cerebrovascular subtypes are needed to determine which conditions may underlie the observed association.

Cultural engagement is strongly socially patterned, and residual confounding remains one of the main challenges in interpreting associations between cultural engagement and health. The present study advances the evidence base by applying negative outcome controls for the first time in this field within a triangulation framework ^29^. While negative controls cannot definitively exclude residual confounding, they offer a valuable assessment of the specificity of observed associations. If cultural engagement simply reflected greater socio-economic advantage, healthier lifestyles, or broader engagement with health-promoting behaviours, similar protective associations would be anticipated across a range of socially patterned outcomes. Yet we found no evidence of associations with cancer incidence or cancer mortality, despite their well-established socio-economic gradients, which is as expected given the absence of plausible mechanisms linking cultural engagement to these outcomes. The findings for CVD are therefore difficult to explain solely by generalised health selection, social advantage, or other unmeasured confounding factors. Together with the robustness of results after excluding early events, which reduce concerns about reverse causation, the consistency of findings across multiple analytical approaches increases confidence that the observed associations are unlikely to be explained entirely by bias or unmeasured confounding.

However, several limitations should be considered. First, the study population consisted predominantly of older White adults, which may limit the generalisability of the findings to younger populations and more ethnically diverse settings. Second, cultural engagement was self-reported, analysed at a single time point, and was limited to selected cultural activities. It is important to note there was a clear dose-response relationship for these findings, which became more pronounced when using an exposure index that allowed more nuanced rating of the frequency and diversity of cultural engagement behaviours. But future studies would benefit from adopting an exposomic approach that captures the cumulative and dynamic nature of cultural experiences over the life course ^12^. Third, although the use of linked hospital admissions and mortality records enabled objective ascertainment of clinically significant cardiovascular events and minimised reporting bias, these outcomes primarily capture more severe manifestations of disease. Consequently, the observed associations may not fully reflect relationships with milder, undiagnosed, or subclinical cardiovascular conditions. Finally, while extensive adjustment was made for sociodemographic, behavioural, and health-related factors and sensitivity analysis further adjusting for the baseline health status, residual confounding cannot be entirely excluded. Unmeasured characteristics, such as personality traits, cognitive factors, or early-life experiences, may still have influenced the observed associations. However, E-value analyses suggest that substantial unmeasured confounding would be required to fully explain away the findings, and previous fixed-effects analyses have indicated minimal influence of unobserved time-invariant factors ^45,46^. Taken together, these findings reduce, but do not eliminate, concerns regarding residual confounding.

## Conclusion

Overall, this study found that more frequent cultural engagement was associated with a lower risk of CVD incidence and cardiovascular mortality among older adults, and the association was robust to sensitivity analyses that further probed considerations of reverse causation, residual confounding or unmeasured confounding, and competing risk. These findings suggest that cultural engagement may represent an important and potentially modifiable determinant of cardiovascular health, with several implications for future research. Conceptually, they suggest the value of exploring cultural engagement further as part of systems-oriented prevention models of CVD. In line with emerging “cultural exposome” models, future cohort studies could consider collecting more detailed information on the qualitative dimensions of cultural engagement, including its modality, diversity, intensity, and social context, to better capture its dynamic and cumulative nature and elucidate potential mechanisms. Further application of advanced causal inference methods is also warranted to strengthen causal evidence and disentangle underlying mechanistic pathways. Such work could provide a foundation for future experimental and quasi-experimental studies testing whether increasing cultural engagement can causally reduce CVD risk.

## Data availability

ELSA data are available through registration with the UK data service (https://beta.ukdataservice.ac.uk/datacatalogue/series/series?id=200011). The linked HES and mortality data cannot be shared directly due to data sharing agreements with NHS England. But applications for data access can be made via the UK Longitudinal Linkage Collaboration: https://ukllc.ac.uk/apply.

## Ethical approval

ELSA received ethical approval from the National Research Ethics Service (07/H0716/48).

## Pre-registered clinical trial number

Not applicable.

## Authors’ contributions

P.Q., A.S., and D.F. designed research; P.Q., A.S., and D.F. performed research; P.Q. analyzed data; P.Q. and D.F. wrote the paper, A.S. and D.F. reviewed and edited the paper. All authors (P.Q., A.S., and D.F.) are responsible for the decision to submit this paper.

## References

1. Diseases GBoC, Collaborators R. Global, regional, and national burden of cardiovascular diseases and risk factors in 204 countries and territories, 1990-2023. Journal of the American College of Cardiology. 2025;86:2167–2243.

2. Stark BA, DeCleene NK, Desai EC, Hsu JM, Johnson CO, Lara-Castor L, LeGrand KE, A PB, Aalipour MA, Aalruz H, et al. Global, Regional, and National Burden of Cardiovascular Diseases and Risk Factors in 204 Countries and Territories, 1990-2023. JACC. 2025;86:2167–2243. doi: 10.1016/j.jacc.2025.08.015

3. Gaffey AE, Gathright EC, Fletcher LM, Goldstein CM. Screening for Psychological Distress and Risk of Cardiovascular Disease and Related Mortality: A SYSTEMATIZED REVIEW, META-ANALYSIS, AND CASE FOR PREVENTION. Journal of Cardiopulmonary Rehabilitation and Prevention. 2022;42:404–415. doi: 10.1097/HCR.0000000000000751

4. Krittanawong C, Maitra NS, Qadeer YK, Wang Z, Fogg S, Storch EA, Celano CM, Huffman JC, Jha M, Charney DS, Lavie CJ. Association of Depression and Cardiovascular Disease. The American Journal of Medicine. 2023;136:881–895. doi: 10.1016/j.amjmed.2023.04.036

5. Valtorta NK, Kanaan M, Gilbody S, Ronzi S, Hanratty B. Loneliness and social isolation as risk factors for coronary heart disease and stroke: systematic review and meta-analysis of longitudinal observational studies. Heart. 2016;102:1009–1016. doi: 10.1136/heartjnl-2015-308790

6. de Witte M, Bradt J, Aithal S, Flynn L, Karkou V, Koch S, Orkibi H, Sajnani N, Berberian M, Fietje N. The Effects of Arts-Based Interventions in the Treatment and Management of Non-Communicable Diseases: An Umbrella Review and Meta-Analyses. 2025.

7. Fancourt D, Finn S. WHO Health Evidence Network Synthesis Reports. In: What is the evidence on the role of the arts in improving health and well-being? A scoping review. Copenhagen: WHO Regional Office for Europe © World Health Organization 2019.; 2019.

8. Daisy Fancourt RW, Andrew Steptoe. Theorising the arts as a health-promoting behaviour. 2026. doi: 10.31234/osf.io/ygr94_v1

9. Fancourt D, Karkou V, Fonagy P. Inherent commonalities between arts-based leisure activities and psychological therapies. The Lancet Psychiatry. 2026.

10. Sonke J, Rodriguez AK, Colverson A, Akram S, Morgan N, Hancox D, Wagner-Jacobson C, Pesata V. Defining “Arts Participation” for Public Health Research. Health Promot Pract. 2024;25:985–996. doi: 10.1177/15248399231183388

11. Warran K, Burton A, Fancourt D. What are the active ingredients of ’arts in health’ activities? Development of the INgredients iN ArTs in hEalth (INNATE) Framework. Wellcome Open Res. 2022;7:10. doi: 10.12688/wellcomeopenres.17414.2

12. Fancourt D, Stringaris A, Sacco PL. Mechanisms underpinning the mental health impact of arts engagement. Nature Reviews Psychology. 2026;5:290–302. doi: 10.1038/s44159-026-00545-2

13. Fancourt D, Aughterson H, Finn S, Walker E, Steptoe A. How leisure activities affect health: a narrative review and multi-level theoretical framework of mechanisms of action. Lancet Psychiatry. 2021;8:329–339. doi: 10.1016/s2215-0366(20)30384-9

14. Zhang E, Wu X, Xu J, Lu F, Wu D, Yin Y, He L, Zhang H, Liu P, Chen Q, Ma W. Effect of music intervention on heart rate variability: a systematic review and meta-analysis of randomized controlled trials. Frontiers in Psychology. 2026;Volume 17 - 2026. doi: 10.3389/fpsyg.2026.1750786

15. Miller M, Mangano CC, Beach V, Kop WJ, Vogel RA. Divergent effects of joyful and anxiety-provoking music on endothelial vasoreactivity. Psychosom Med. 2010;72:354–356. doi: 10.1097/PSY.0b013e3181da7968

16. McCrary JM, Altenmüller E. Mechanisms of Music Impact: Autonomic Tone and the Physical Activity Roadmap to Advancing Understanding and Evidence-Based Policy. Front Psychol. 2021;12:727231. doi: 10.3389/fpsyg.2021.727231

17. Qin P, Finn S, Fancourt D. Serum proteomic correlates of arts and cultural engagement: implications for novel biological pathways linking arts to health. medRxiv. 2026:2026.2001. 2009.26343769.

18. Sonke J, Tan MKB, Lee JB, Pesata V, Akram S, Golden T, Morgan-Daniel J, Oduntan S, Abdulla S, Fancourt D, et al. The arts for disease prevention and health promotion: a systematic review. Nat Med. 2025;31:3907–3916. doi: 10.1038/s41591-025-03962-7

19. Fancourt D, Tymoszuk U. Cultural engagement and incident depression in older adults: evidence from the English Longitudinal Study of Ageing. Br J Psychiatry. 2019;214:225–229. doi: 10.1192/bjp.2018.267

20. Benjing C, Huaixuan S, Xiufang S. The association between cultural engagement and mental health in Chinese higher vocational students: a cross-sectional study. Sci Rep. 2026;16:2226. doi: 10.1038/s41598-025-32007-9

21. Finn S, Bone JK, Fancourt D, Warran K, Mak HW. Longitudinal Associations Between Cultural Engagement and Mental and Social Well-Being: A Fixed-Effects Analysis of the English Longitudinal Study of Ageing. J Gerontol B Psychol Sci Soc Sci. 2025;80. doi: 10.1093/geronb/gbaf074

22. Qin P, Steptoe A, Fancourt D. Cultural engagement and mental disorders: A prospective negative control analysis of the English Longitudinal Study of Ageing with linked Hospital Episode Statistics. medRxiv. 2026:2026.2006. 2005.26354991.

23. Väänänen A, Murray M, Koskinen A, Vahtera J, Kouvonen A, Kivimäki M. Engagement in cultural activities and cause-specific mortality: Prospective cohort study. Preventive Medicine. 2009;49:142–147. doi: 10.1016/j.ypmed.2009.06.026

24. Løkken BI, Merom D, Sund ER, Krokstad S, Rangul V. Association of engagement in cultural activities with cause-specific mortality determined through an eight-year follow up: The HUNT Study, Norway. PLoS One. 2021;16:e0248332.

25. Jensen A, Pirouzifard M, Lindström M. Arts and culture engagement and mortality: A population-based prospective cohort study. Scandinavian Journal of Public Health. 2024;52:511–520.

26. Johansson S-E, Jansåker F, Sundquist K, Bygren LO. A longitudinal study of the association between attending cultural events and coronary heart disease. Communications medicine. 2023;3:72.

27. Conrad N, Molenberghs G, Verbeke G, Zaccardi F, Lawson C, Friday JM, Su H, Jhund PS, Sattar N, Rahimi K, et al. Trends in cardiovascular disease incidence among 22 million people in the UK over 20 years: population based study. BMJ. 2024;385:e078523. doi: 10.1136/bmj-2023-078523

28. Matsuyama Y, Kiuchi S, Aida J. Cultural engagement and physiological ageing: a fixed-effects analysis. J Epidemiol Community Health. 2026. doi: 10.1136/jech-2025-225753

29. Fancourt D, Bone JK. Advancing observational research on arts and health: theory-informed approaches using the RADIANCE framework. American Journal of Epidemiology. 2026;195:1195–1200.

30. Steptoe A, Breeze E, Banks J, Nazroo J. Cohort profile: the English longitudinal study of ageing. Int J Epidemiol. 2013;42:1640–1648. doi: 10.1093/ije/dys168

31. Ho FK, Mark PB, Lees JS, Pell JP, Strawbridge RJ, Kimenai DM, Mills NL, Woodward M, McMurray JJ, Sattar N. A proteomics-based approach for prediction of different cardiovascular diseases and dementia. Circulation. 2025;151:277–287.

32. Lipsitch M, Tchetgen Tchetgen E, Cohen T. Negative controls: a tool for detecting confounding and bias in observational studies. Epidemiology. 2010;21:383–388. doi: 10.1097/EDE.0b013e3181d61eeb

33. Wilcox NS, Amit U, Reibel JB, Berlin E, Howell K, Ky B. Cardiovascular disease and cancer: shared risk factors and mechanisms. Nature Reviews Cardiology. 2024;21:617–631.

34. Hei Wan Mak, Ying Chen, Christos A. Makridis, Dorota Weziak-Bialowolska, Eric S. Kim, Fancourt D. Arts engagement as part of broader health behaviour patterns in 22 countries. OSF. 2026. doi: 10.31235/osf.io/93av4_v1

35. Floud S, Balkwill A, Sweetland S, Brown A, Reus EM, Hofman A, Blacker D, Kivimaki M, Green J, Peto R, et al. Cognitive and social activities and long-term dementia risk: the prospective UK Million Women Study. Lancet Public Health. 2021;6:e116–e123. doi: 10.1016/s2468-2667(20)30284-x

36. VanderWeele TJ, Ding P. Sensitivity Analysis in Observational Research: Introducing the E-Value. Ann Intern Med. 2017;167:268–274. doi: 10.7326/m16-2607

37. Bosco E, Hsueh L, McConeghy KW, Gravenstein S, Saade E. Major adverse cardiovascular event definitions used in observational analysis of administrative databases: a systematic review. BMC Medical Research Methodology. 2021;21:241. doi: 10.1186/s12874-021-01440-5

38. Suh JW, Floud S, Reeves GK, Cairns BJ, Wright FL. Multimorbidity of cardiovascular disease subtypes in a prospective cohort of 1.2 million UK women. Open Heart. 2023;10. doi: 10.1136/openhrt-2023-002552

39. Zhang C, Cheng Y, Luo D, Wang J, Liu J, Luo Y, Zhou W, Zhuo Z, Guo K, Zeng R, et al. Association between cardiovascular risk factors and colorectal cancer: A systematic review and meta-analysis of prospective cohort studies. EClinicalMedicine. 2021;34:100794. doi: 10.1016/j.eclinm.2021.100794

40. El-Rayes M, Nardi Agmon I, Yu C, Osataphan N, Yu HA, Hope A, Sacher A, Yu AF, Abdel-Qadir H, Thavendiranathan P. Lung cancer and cardiovascular disease: common pathophysiology and Treatment-Emergent toxicity. Cardio Oncology. 2025;7:325–344.

41. Garcia L, Pearce M, Abbas A, Mok A, Strain T, Ali S, Crippa A, Dempsey PC, Golubic R, Kelly P. Non-occupational physical activity and risk of cardiovascular disease, cancer and mortality outcomes: a dose–response meta-analysis of large prospective studies. British journal of sports medicine. 2023;57:979–989.

42. Paraskevaidis I, Tsougos E, Kourek C. One Syndrome, Many Faces: A Unified Perspective on Heart Failure Phenotypes. Int J Mol Sci. 2025;26. doi: 10.3390/ijms26188960

43. Yılmaz H, Bayraktutan U. Cerebral Small Vessel Disease: Therapeutic Approaches Targeting Neuroinflammation, Oxidative Stress, and Endothelial Dysfunction. Curr Issues Mol Biol. 2025;47. doi: 10.3390/cimb47040232

44. Low A, Mak E, Rowe JB, Markus HS, O’Brien JT. Inflammation and cerebral small vessel disease: A systematic review. Ageing Res Rev. 2019;53:100916. doi: 10.1016/j.arr.2019.100916

45. Fancourt D, Steptoe A. Cultural engagement and mental health: Does socio-economic status explain the association? Soc Sci Med. 2019;236:112425. doi: 10.1016/j.socscimed.2019.112425

46. Mak HW, Noguchi T, Bone JK, Wels J, Gao Q, Kondo K, Saito T, Fancourt D. Hobby engagement and mental wellbeing among people aged 65 years and older in 16 countries. Nature Medicine. 2023;29:2233–2240. doi: 10.1038/s41591-023-02506-1

