## Supplemental material for "Cultural engagement and hospital-treated cardiovascular diseases: A 20-year prospective cohort analysis of the English Longitudinal Study of Ageing"

Email: p.qin@ucl.ac.uk

### Supplementary Table 1. Incidence rate of each cardiovascular outcome

| Disease | ICD-10 | N | Cases | Follow-up duration Median (IQR) | Incidence (%) | Incidence rate (per 1000 person-year) |
| --- | --- | --- | --- | --- | --- | --- |
| CVD incidence | I20–I25, I60–I64, I50, I70-I74, CVD death I00–I99 | 6787 | 2506 | 16.89 (10.57) | 36.92 | 26.65 |
| CVD mortality | Death causes: I00–I99 | 7427 | 1001 | 19.83 (0.41) | 13.48 | 7.22 |
| CHD | I20-I25 | 6896 | 1310 | 18.37 (9.78) | 19.00 | 13.27 |
| Stroke | I60–I64 | 7371 | 556 | 18.96 (8.31) | 7.54 | 5.03 |
| Heart failure | I50 | 7327 | 1094 | 18.88 (8.43) | 14.93 | 10.00 |
| PAD | I70-I74 | 7349 | 586 | 18.96 (8.31) | 7.97 | 5.32 |
| **Negative control diseases** | | | | | | |
| Cancer | C00-C97 | 7075 | 1952 | 17.01 (10.07) | 27.59 | 19.64 |
| Cancer-related mortality | Death causes: C00-C97 | 7427 | 1084 | 19.83 (0.41) | 14.6 | 7.88 |

CVD, cardiovascular disease; CHD, coronary heart disease; PAD, peripheral artery disease

**Supplementary Table 2. Sensitivity analysis using different definitions of cardiovascular outcomes and negative control outcomes**

| | | | **Model 1** | | **Model 2** | | **Model 3** | |
|---|---|---|---|---|---|---|---|---|
| **Diseases** | **ICD-10 code** | **Cultural engagement** | **HR (95% CI)** | **P** | **HR (95% CI)** | **P** | **HR (95% CI)** | **P** |
| CVD | I21–I22; I60–I64; CVD death: I00–I99 | Infrequent | 0.84 (0.74-0.95) | **0.008** | 0.89 (0.78-1.02) | 0.085 | 0.86 (0.75-0.99) | **0.032** |
| | | Frequent | 0.66 (0.56-0.77) | **<0.001** | 0.71 (0.61-0.84) | **<0.001** | 0.68 (0.58-0.81) | **<0.001** |
| Cerebrovascular disease | I60-I69 | Infrequent | 0.84 (0.71-0.99) | **0.039** | 0.88 (0.74-1.03) | 0.120 | 0.87 (0.73-1.03) | 0.117 |
| | | Frequent | 0.69 (0.57-0.84) | **<0.001** | 0.73 (0.60-0.88) | **0.001** | 0.71 (0.58-0.87) | **0.001** |
| Heart failure | I50, I11.0, I13.0, I13.2 | Infrequent | 0.77 (0.65-0.91) | **0.002** | 0.8 (0.68-0.95) | **0.01** | 0.8 (0.67-0.95) | **0.012** |
| | | Frequent | 0.65 (0.54-0.79) | **<0.001** | 0.69 (0.57-0.83) | **<0.001** | 0.68 (0.56-0.83) | **<0.001** |
| **Negative control outcomes** | | | | | | | | |
| Lung cancer | C33-C34 | Infrequent | 0.84 (0.58, 1.21) | 0.349 | 0.96 (0.66, 1.39) | 0.826 | 1.01 (0.68, 1.49) | 0.967 |
| | | Frequent | 0.62 (0.4, 0.96) | **0.031** | 0.77 (0.5, 1.19) | 0.237 | 0.76 (0.48, 1.21) | 0.250 |
| Colorectal cancer | C18-C20 | Infrequent | 1.11 (0.74, 1.65) | 0.620 | 1.13 (0.75, 1.69) | 0.555 | 1 (0.65, 1.52) | 0.990 |
| | | Frequent | 1.17 (0.76, 1.80) | 0.469 | 1.17 (0.76, 1.81) | 0.476 | 1.09 (0.69, 1.71) | 0.709 |

Model adjusted for age, gender, ethnicity, education, marital status, wealth, employment, occupational status, smoking, alcohol drinking, sedentary behaviour, living alone, social isolation and engagement in other community activities at baseline.

**Supplementary Table 3. Association between cultural engagement and cardiovascular diseases using tertiles of cultural engagement that considered the frequency and diversity (range 0-15)**

| | | **Model 1** | | **Model 2** | | **Model 3** | |
|---|---|---|---|---|---|---|---|
| **Diseases** | **Cultural engagement** | **HR (95% CI)** | **P** | **HR (95% CI)** | **P** | **HR (95% CI)** | **P** |
| CVD incidence | Tertile 2 | 0.84 (0.75-0.93) | **0.001** | 0.88 (0.79-0.97) | **0.014** | 0.88 (0.79-0.98) | **0.021** |
| | Tertile 3 | 0.69 (0.61-0.78) | **<0.001** | 0.74 (0.65-0.84) | **<0.001** | 0.74 (0.65-0.84) | **<0.001** |
| CVD mortality | Tertile 2 | 0.8 (0.68-0.93) | **0.005** | 0.83 (0.71-0.98) | **0.029** | 0.78 (0.66-0.93) | **0.005** |
| | Tertile 3 | 0.68 (0.56-0.83) | **<0.001** | 0.72 (0.59-0.88) | **0.001** | 0.67 (0.54-0.83) | **<0.001** |
| CHD | Tertile 2 | 0.87 (0.75-1.01) | 0.064 | 0.91 (0.78-1.05) | 0.196 | 0.91 (0.78-1.06) | 0.242 |
| | Tertile 3 | 0.76 (0.64-0.9) | **0.001** | 0.81 (0.68-0.96) | **0.015** | 0.82 (0.69-0.98) | **0.028** |
| Stroke | Tertile 2 | 0.95 (0.76-1.18) | 0.627 | 0.98 (0.78-1.22) | 0.841 | 0.96 (0.76-1.21) | 0.712 |
| | Tertile 3 | 0.72 (0.55-0.94) | **0.015** | 0.74 (0.57-0.97) | **0.032** | 0.71 (0.53-0.93) | **0.015** |
| Heart failure | Tertile 2 | 0.79 (0.67-0.92) | **0.003** | 0.83 (0.7-0.97) | **0.019** | 0.83 (0.7-0.98) | **0.029** |
| | Tertile 3 | 0.69 (0.57-0.83) | **<0.001** | 0.73 (0.6-0.88) | **0.001** | 0.72 (0.59-0.87) | **0.001** |
| PAD | Tertile 2 | 0.82 (0.65-1.02) | 0.08 | 0.91 (0.72-1.14) | 0.393 | 0.9 (0.71-1.15) | 0.397 |
| | Tertile 3 | 0.79 (0.61-1.02) | 0.066 | 0.9 (0.7-1.17) | 0.443 | 0.93 (0.71-1.22) | 0.593 |

CVD, cardiovascular disease; CHD, coronary heart disease; PAD, peripheral artery disease

Model 1 adjusted for socio-demographic and economic factors (age, gender, ethnicity, education, marital status, wealth, employment, and occupational status) at baseline.

Model 2 further adjusted for lifestyle factors (smoking, alcohol drinking, and sedentary behavior) at baseline.

Model 3 further adjusted for social covariates (living alone, social isolation and engagement in other community activities) at baseline.

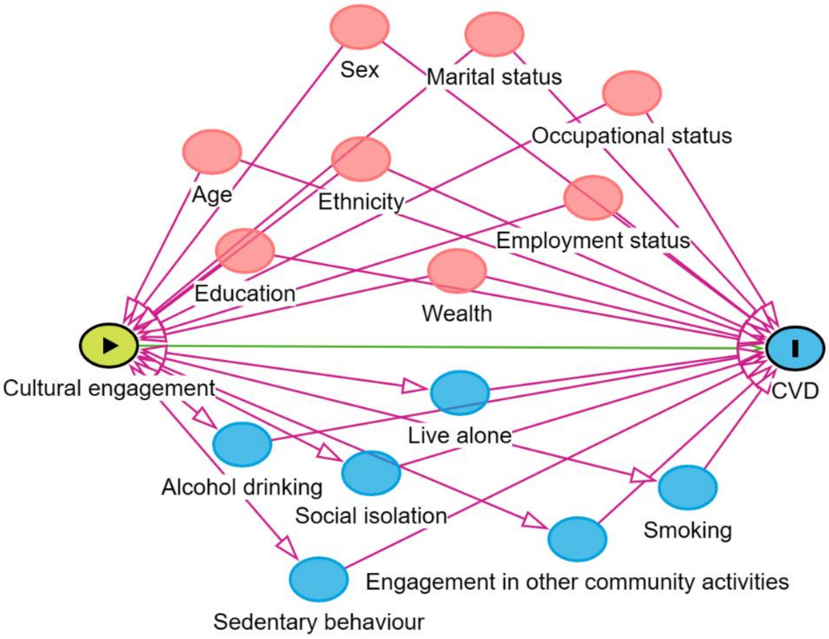


**Supplementary Figure 1. Simplified directed acyclic graph illustrating the assumed causal relationships between cultural engagement, potential confounders, and cardiovascular outcomes**

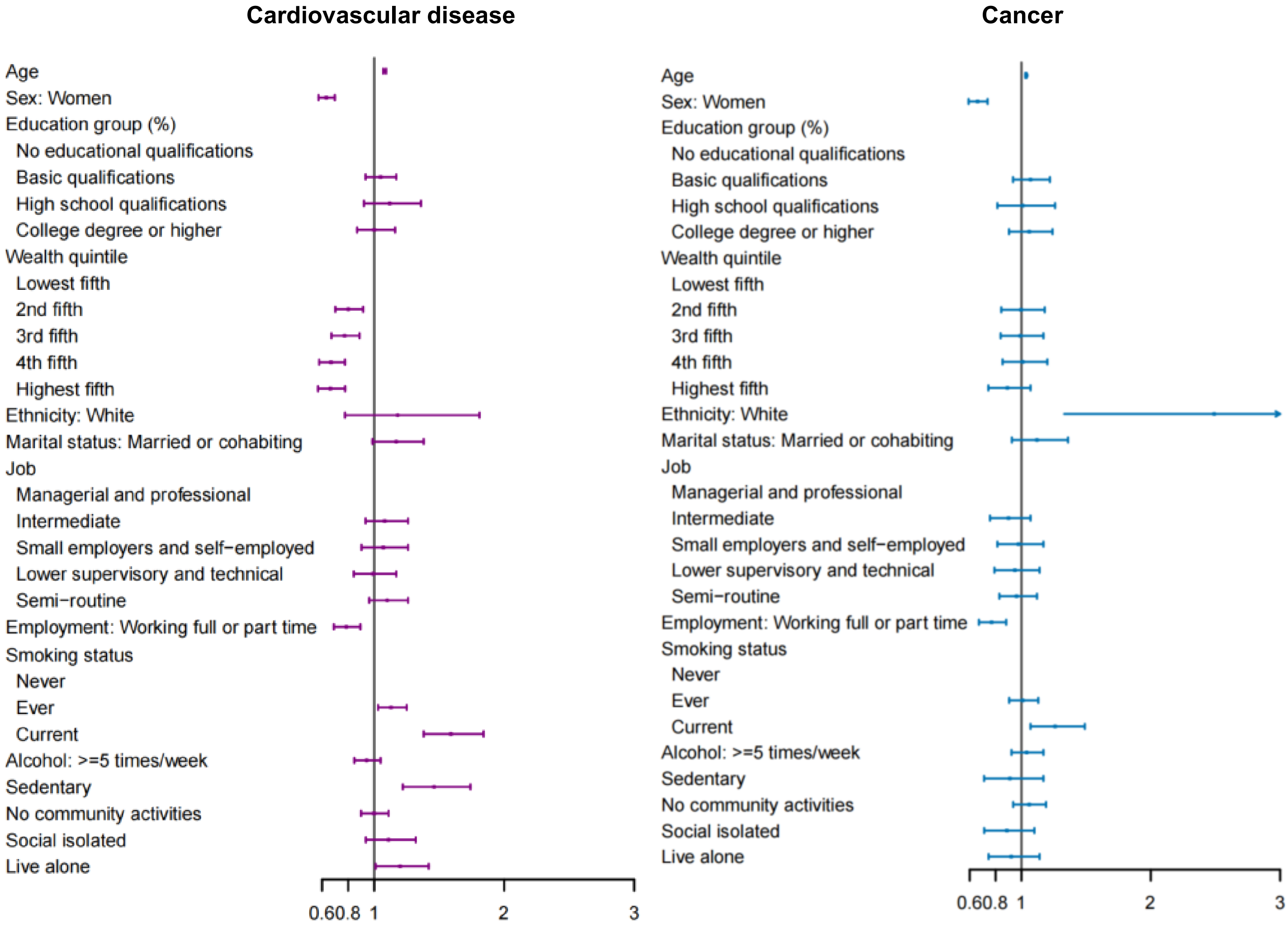


**Supplementary Figure 2 A panel of regression of baseline characteristics predicting CVD and cancer**

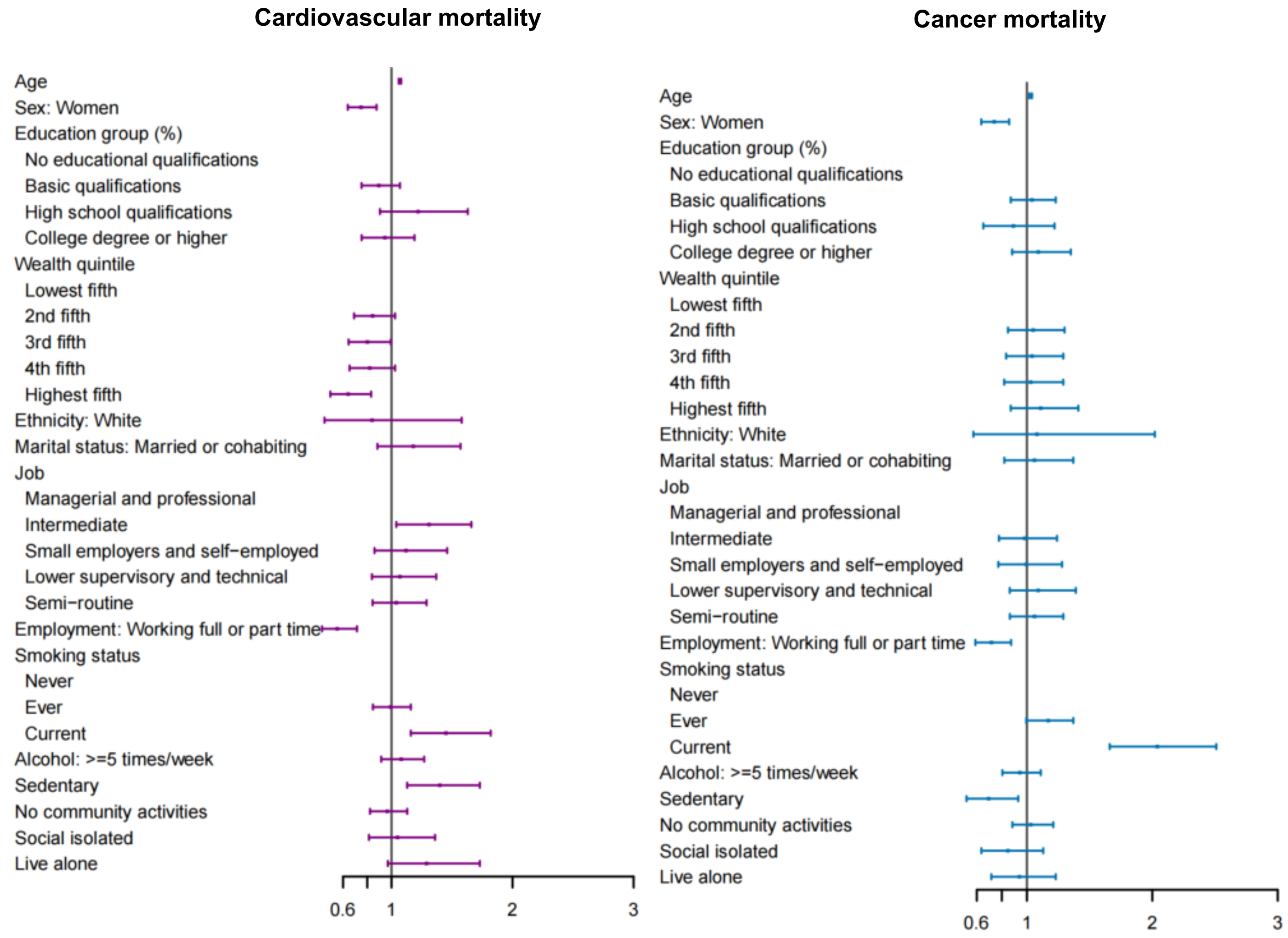


**Supplementary Figure 3 A panel of regression of baseline characteristics predicting cardiovascular mortality and cancer mortality**
